# Depression symptoms and risk of mortality according to cardiovascular disease status: Multi-cohort studies

**DOI:** 10.64898/2026.12.16.26370707

**Authors:** Seyed Ehsan Mousavi, Frederick K. Ho, Steven Bell, G. David Batty

**Affiliations:** Neurosciences Research Center, Tabriz University of Medical Sciences, Tabriz, Iran; Social Determinants of Health Research Center, Tabriz University of Medical Sciences, Tabriz, Iran; School of Health and Wellbeing, University of Glasgow, Glasgow, UK; Department of Behavioural Science and Health, University College London, London, UK; Department of Epidemiology and Public Health, University College London, London, UK

**Author notes:** Correspondence: David Batty, Department of Epidemiology and Public Health, University College London, 1-19 Torrington Place, London, UK, WC1E 6BT.

## Abstract

**Background:** Although depression is regarded as a risk factor for mortality in cardiovascular disease (CVD) patients, corresponding evidence in large, general population-based (non-patient) cohorts is scarce and lacking from position statements. We compared the relationship between depression and mortality in people with and without existing CVD.

**Methods:** We used data from the US National Health and Nutrition Examination Survey (NHANES; 7 cohorts, N=31,211) alongside UK Biobank (1 cohort, N=467,257), our replication cohort. In both, baseline depression symptoms were captured using the 2-item Patient Health Questionnaire; existing CVD and covariate data were assessed using similar protocols; and individuals were linked to national registries for cause-specific mortality. Results: In NHANES, a mean of 7.5 (SD 4) years of mortality surveillance gave rise to 1,047 deaths from all causes in 3,331 people with existing CVD, and 2,037 deaths in the 27,880 without CVD. After multivariable adjustment, there was a positive depression–mortality association in both CVD patients (hazard ratio [95% confidence interval] for possible depression versus no symptoms: 1.41 [1.11–1.81]) and people without CVD (1.73 [1.42–2.10]). The same pattern of results was apparent in UK Biobank. The strength of the depression–death association was greater than corresponding estimates for the majority of conventional CVD risk factors and similar to those for the social determinants of health. Excess mortality in people with possible depression was also apparent in those who were otherwise classified as low CVD risk.

**Conclusions:** In people with and without established CVD, the association between depression and mortality risk was independent of conventional risk factors and at least as strong as most of them. That excess mortality in low-risk people with depression was also found implicates a need for identification and treatment of this psychiatric disorder for the avoidance of CVD and premature death.

**What are the Clinical Implications?:** • In NHANES, depression was as strongly related to death as most conventional cardiovascular risk factors, such as diabetes, heavy alcohol intake, and low HDL cholesterol, and comparable to social determinants of health such as poverty.

• That excess mortality was also apparent in people otherwise at low risk suggests that favorable levels of other risk factors do not offset the impact of depression.

• Depression screening, already recommended for patients with cardiovascular disease, may also be warranted in the general population, and a brief (2-item) questionnaire had the capacity to identify people in this regard.

• Consideration should be given to the inclusion of depression in policy statements for the avoidance of premature mortality and cardiovascular disease.

## Introduction

It is well recognized that the global burdens of cardiovascular disease (CVD) and depression are considerable,^1^ and a reduction in both is a 2030 Sustainable Development Goal.^2^ Importantly, there is also growing evidence of an inter-relationship. In a series of studies conducted over four decades, CVD patients co-morbid with depression had a worse prognosis at follow-up, including a shorter life expectancy and higher rates of CVD mortality than their depression-free counterparts.^3–5^ The impact of this psychological disorder appears to be independent of explanatory factors such as socioeconomic status, health behaviors, and biomarkers.^3–5^

In a parallel and more recent literature, etiologically oriented studies of general population-based (non-patient) cohorts have examined whether depression is also related to the development of CVD. While this evidence base is suggestive of a positive association between depression symptoms and CVD mortality,^4,6,7^ it is also characterized by methodological shortcomings. First, with rare exceptions,^8–10^ the modest statistical power of existing studies has inhibited insights into mortality risk across the full spectrum of depression severity, including sub-diagnostic thresholds. Second, relatedly, small-scale studies also hamper examination of the depression–CVD association in different contexts, most obviously by sex, where differential effects of depression on death may be anticipated because men are not only less likely than women to report depression^11^ but are also less willing to seek medical attention when they do.^12^ Third, that many studies relate the multi-component trait of psychological distress – a composite of anxiety, depression, and low self-esteem – to mortality risk^10,13^ limits understanding of which specific psychiatric characteristic would be the target of treatment. Owing to these uncertainties about the impact of depression on the occurrence of CVD in community samples, international prevention guidelines have focused on the importance of screening for depression in CVD patients only.^14–16^

The present analyses have three objectives. First, we present a direct comparison of the relationship between depression and mortality in people with *and* without existing CVD. Within each of these groups, the high statistical power permits scrutiny of mortality risk across the spectrum of depression symptom severity. The most comprehensive prior analyses of large-scale studies have been based on cohorts from which people with existing CVD have been omitted from the analytical sample.^8–10^ Second, in patient and non-patient groups we contextualize our results for depression symptoms by comparing the strength of these effect estimates with those for both conventional risk factors (e.g., raised blood pressure, cholesterol) and the social determinants of health (e.g., educational achievement, poverty). Third, to explore whether successful modification of these risk factors might mitigate the impact of depression on mortality, we summarize this association in low risk individuals (i.e., physically active, a cigarette non-smoker, normotensive, and so on). If depression continues to be related to elevated rates of mortality even in these low-risk subgroups, this raises the possibility that successful treatment of depression is required rather than standard risk factor modification alone. Our primary analyses are of data from the US National Health and Nutrition Examination Survey (NHANES), and we seek to replicate them in UK Biobank.

## Methods

### Study design and participants

The sampling and procedures for NHANES^17^ and UK Biobank,^18,19^ both prospective cohort studies, have been well described. In brief, baseline data collection in NHANES took place in study members’ homes, and in mobile examination centers, in the USA between 2005 and 2018. The seven survey cycles with data on depression comprise 70,190 individuals (35,481 women) at study induction (response ranged from 49% to 80%). Baseline data collection in UK Biobank was from 2006 to 2010 in geographically disparate research centers, yielding a sample of 502,366 people (273,289 women) aged 40 to 69 years (response 5.5%).

Ethical approval for NHANES was provided by the US National Center for Health Statistics Research Ethics Review Board (Protocols #2005-06, #2011-17, and #2018-01), and for UK Biobank by the UK North West Multi-centre Research Ethics Committee. Individuals from both studies provided written informed consent to participate. The preparation of this paper conforms to the Strengthening the Reporting of Observational Studies in Epidemiology (STROBE) statement.^20^

### Assessment of baseline depression symptoms

In both NHANES and UK Biobank, the Patient Health Questionnaire (PHQ) was used to capture depression symptoms. A depression screening device that is recommended by the American Heart Association for use in cardiac patients,^15^ it has high construct, criterion,^21^ and predictive validity.^22^ We utilized data from the two items common to both studies (“PHQ-2”) concerning the frequency of depressed mood and anhedonia (reduced capacity for pleasure) over the preceding two-week period (response options: “not at all” to “nearly every day”). Scores on the individual items ranged between 0 and 3, with a higher value denoting greater symptom severity (supplemental box 1). From a total of 0 to 6, we derived three categories for depression symptoms: “normal” (score 0); “mild depression” (1–2); and “possible depression” (≥3).

### Assessment of baseline cardiovascular disease and covariate data

In both studies, baseline cardiovascular disease and covariate data were collected using similar procedures. CVD at study induction was denoted by self-report of health professional-diagnosed congestive heart failure, coronary heart disease, angina pectoris, heart attack, and/or stroke. These self-reported data have high agreement with gold-standard clinical records.^23,24^

We utilized data on self-reported cigarette smoking (current, former, never), alcohol intake (units/week in last year), and physical activity based on type of exercise (vigorous; moderate; low; none). Educational attainment (NHANES categories: less than high school; high school graduate; some college or associate degree; and college graduate or higher), household income, and, in NHANES only, marital/cohabitation status (married, living with partner; widowed, divorced, separated; never married), employment status, and access to healthcare were also self-declared. The ratio of family income to poverty was estimated by dividing income by the US

Department of Health and Human Services poverty threshold for the survey year; higher ratios denote greater socioeconomic advantage (NHANES only; UK Biobank recorded household income alone).^25^ Race/ethnicity (NHANES only) was self-reported and categorized according to the US Office of Management and Budget:^26^ non-Hispanic White; non-Hispanic Black; Hispanic (Mexican American and other Hispanic); and “other” race/ethnicity (comprises non-Hispanic Asian, American Indian/Alaska Native, Native Hawaiian/Other Pacific Islander, and people identifying as multiracial).

Height and weight were used to derive body mass index (BMI) from the usual formula.^27^ The mean of three auscultatory blood pressure readings was used in NHANES (two automated readings in UK Biobank).^18,28^ Serum total and high-density lipoprotein (HDL) cholesterol levels were analyzed from venous samples collected following standardized protocols. Pulmonary function (UK Biobank only), based on forced expiratory volume in one second, was the best of three satisfactory exhalations.

### Ascertainment of all-cause and CVD mortality

Participants in both studies were linked to country-wide mortality registries using the procedures of the National Death Index (NHANES) and National Health Service Central Registry (UK Biobank).^29^ Underlying cause of death for cardiovascular disease, extracted from death certificate data, was coded according to the tenth revision of the International Classification of Diseases (ICD) (codes I20-5, I50, I60-70, I73, and I74).^29^

### Derivation of the analytical sample and data analysis

We excluded NHANES participants younger than 20 years owing to the very low number of CVD patients (figure 1). After exclusion of those with missing data, the analytical sample comprised 31,211 people in NHANES and 467,257 in UK Biobank. In NHANES analyses of baseline characteristics according to depression category, inclusion in (versus omission from) the analytical sample, and baseline CVD, frequencies are unweighted, while percentages, means, and standard deviations are survey-weighted estimates for the US population.^30,31^ To maximize sample size in analyses of social determinants and CVD risk factors, each factor was analyzed in all participants with data on it (supplemental tables 8–11).

**Figure 1.**
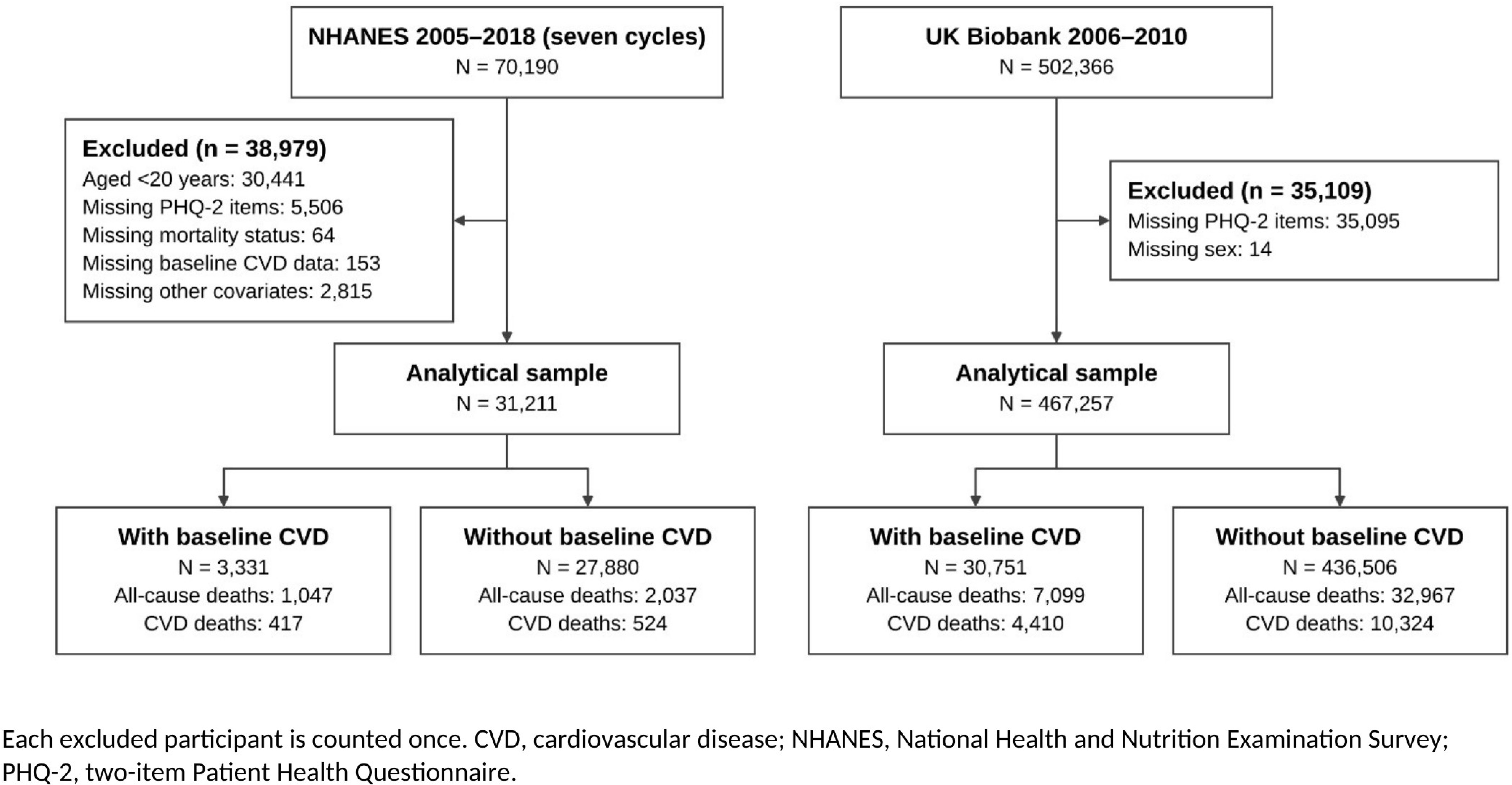
Derivation of the analytical samples in NHANES and UK Biobank.

To summarize the relationship between depression symptoms and mortality, hazard ratios and accompanying 95% confidence intervals were computed using Cox regression models.^32^ Follow-up ran from baseline to the date of death or the end of follow-up (December 31 2019 in NHANES; November 30 2022 in UK Biobank), whichever came first. In preliminary analyses, there was no clear evidence of sex differences in the relationship between depression and the mortality endpoints. Data for men and women were therefore pooled, and effect estimates were initially adjusted for age and sex (“minimally adjusted”), then additionally for a combination of health behaviors (physical activity, alcohol intake, cigarette smoking), indicators of socioeconomic status (education, income), and biomarkers (systolic blood pressure, pulmonary function [UK Biobank only], body mass index, total cholesterol) (“maximally adjusted”).

To contextualize the association of depression symptoms with mortality risk, we compared age- and sex-adjusted hazard ratios for depression with those for conventional CVD risk factors and social determinants of health in NHANES (categories and cut-offs are given in supplemental tables 8 and 9). Lastly, in low-risk subgroups based on these characteristics, we examined whether the depression–mortality relationship persisted. Low CVD risk was defined by favorable levels of individual risk factors. Analyses were conducted using Stata version 15 and R version 4.3.2.

## Results

The flow of NHANES participants into the analytical samples comprising those with and without baseline CVD is shown in figure 1. Of the 31,211 people (15,884 women) meeting our inclusion criteria, 3,331 reported CVD at baseline and 27,880 were free of the condition. Compared with the analytical sample, study members omitted owing to missing data were somewhat more likely to be from an ethnic minority group, to have less than a high school education, to be physically inactive, and to have possible depression (supplemental table 1). Relative to the unaffected group, people with existing CVD were older and more likely to be male, non-Hispanic White, to have less than a high school education, to be physically inactive, to be a former or current cigarette smoker, and to have diabetes and higher blood pressure (supplemental table 2). People with baseline CVD were also twice as likely to have possible depression (14.8%) relative to those without (7.2%).

Supplemental table 3 (with CVD) and supplemental table 4 (without CVD) depict baseline characteristics according to depression symptoms in NHANES. In both groups, people with higher depression scores were more likely to be female, younger (baseline CVD group only), from an ethnic minority group, and to have lower educational attainment. Risk factor levels were typically less favorable in study members reporting a greater burden of depression symptoms as evidenced by a higher prevalence of physical inactivity, diabetes, and cigarette smoking. While body weight and alcohol consumption were also marginally elevated in the higher-scoring depression categories, there was little variation in systolic blood pressure.

In NHANES, a mean duration of 7.5 (SD 4) years of mortality surveillance gave rise to 1,047 deaths from all causes in the 3,331 people with baseline CVD, and 2,037 deaths in the 27,880 without the condition (figure 1). In age- and sex-adjusted analyses, there was a positive relationship between depression symptoms and mortality from all causes and CVD, whereby the highest rates were apparent in people with possible depression and intermediate risk was seen in those reporting mild symptoms (supplemental table 5). The depression–mortality gradient was generally steeper in people who were free of baseline CVD relative to CVD patients, but there was no evidence that these slopes differed statistically in analyses of all-cause or CVD mortality (P for interaction ≥0.56). After taking into account the differences in baseline risk factors across the depression groups, there was attenuation in the magnitude of the hazard ratios for both mortality endpoints but the pattern of association remained (figure 2; supplemental table 6). In UK Biobank, a mean duration of 13.7 (SD 2.0) years of mortality surveillance produced 7,099 deaths from all causes in 30,751 people with baseline CVD and 32,967 in the 436,506 without the condition (figure 1). Results were similar to those in NHANES: the depression–death gradient was directionally consistent but somewhat shallower, and did not differ by baseline CVD (P for interaction ≥0.10) (figure 2; supplemental table 7).

**Figure 2.**
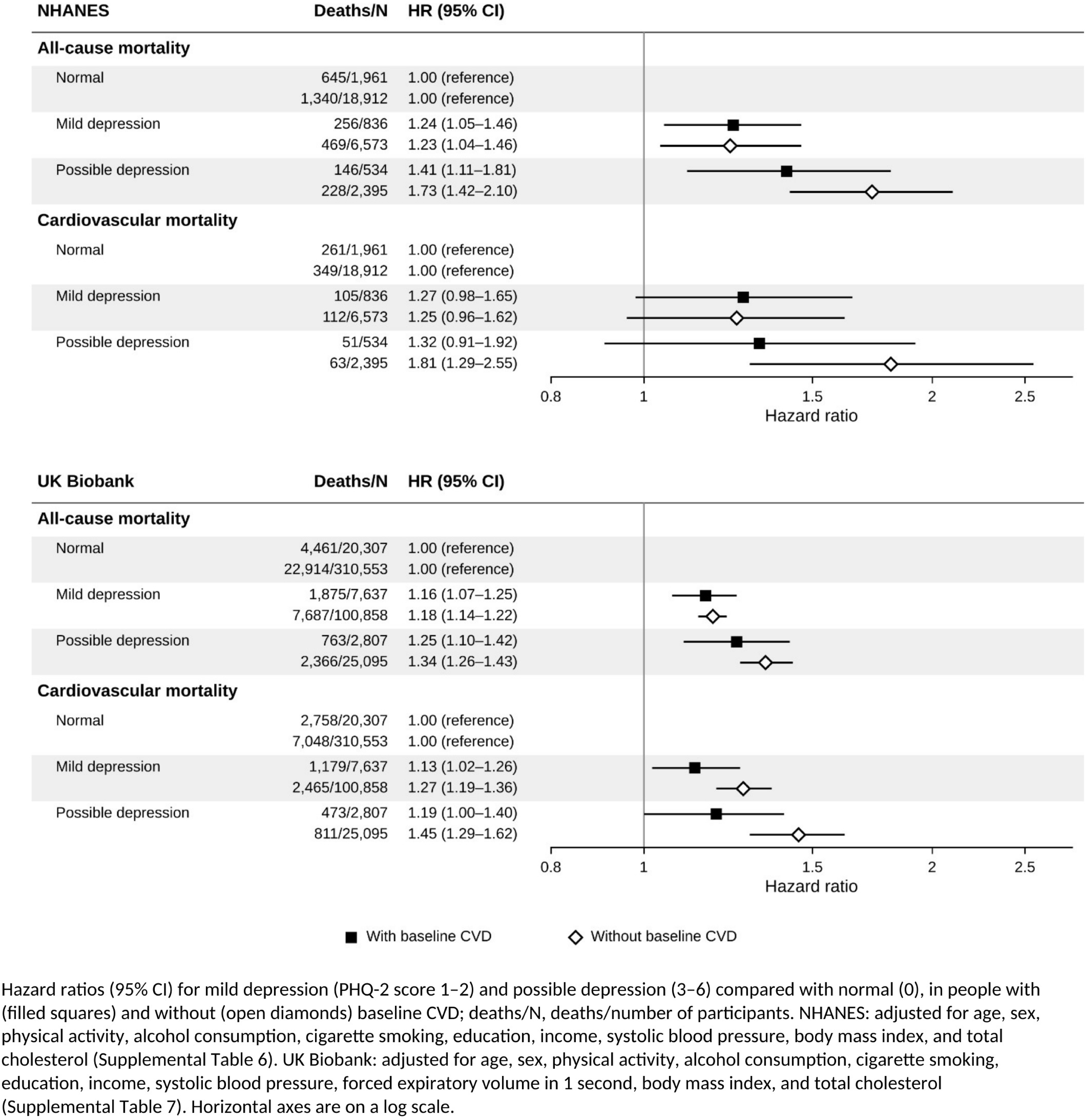
Association between depression symptoms and mortality according to baseline CVD in NHANES and UK Biobank: maximally adjusted analyses.

Next, we contextualized the role of depression in mortality risk by comparing hazard ratios for this trait alongside those for the social determinants of health and conventional risk factors (figure 3; supplemental tables 8 and 9). Possible depression yielded a hazard ratio similar to that for more widely used risk indices. Specifically, in people free of baseline CVD, the doubling of mortality rates for all causes (2.24 [1.83–2.75]) and CVD (2.22 [1.61–3.07]) in individuals with possible depression was greater than corresponding estimates for basic educational achievement, diabetes, obesity, hypertension, hypercholesterolemia, low HDL cholesterol, and heavy alcohol intake, and commensurate with those for physical inactivity and current cigarette smoking. Similar observations were apparent in the CVD patients.

**Figure 3.**
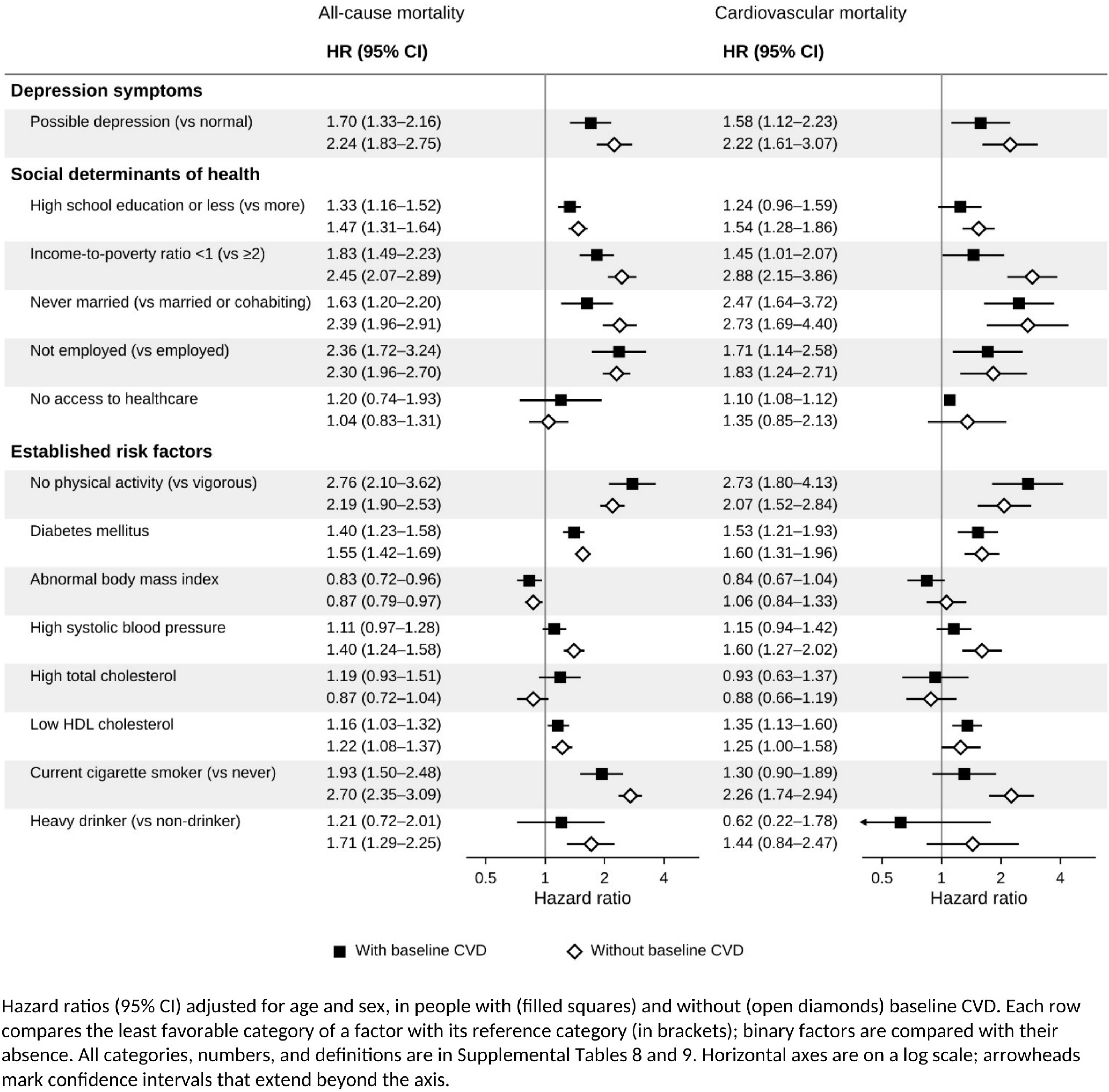
Association between depression symptoms, social determinants of health, and established risk factors with mortality in individuals with and without baseline CVD in NHANES: minimally adjusted analyses.

To explore whether having a low background risk might mitigate the impact of depression on mortality, we summarized this association in individuals who, irrespective of CVD history, were physically active, cigarette non-smokers, normotensive, and so on. In people without baseline CVD, depression symptoms continued to be related to higher rates of death from all causes (supplemental table 10) and CVD (supplemental table 11) in low-risk groups, with hazard ratios similar in magnitude to those in the full sample (supplemental figure 1).

Similar findings were apparent in people with existing CVD.

We conducted a series of sensitivity analyses. First, we scrutinized the shape of the depression–death relationship in more detail by disaggregating depression symptom scores beyond the conventional three-category classification used in the main analyses (supplemental table 12 and supplemental figure 2). The association was more convincingly stepwise in study members free of baseline CVD, although a positive relationship was still apparent in those with CVD. While mortality risk was raised at lower levels of symptom severity, confidence intervals sometimes included unity. Second, baseline CVD was based on self-reported diagnosis, so it is plausible that some study members classified as being CVD-free nonetheless had uncaptured sub-diagnostic symptoms. Uncaptured symptoms such as chest pain may give rise to low mood and it could be the former that is generating an elevated risk of mortality rather than depression itself. To address this possible reverse causality, we excluded participants who died within the first 3 years of follow-up, on the somewhat arbitrary assumption that deaths ascribed to hidden CVD would have occurred during this period. In people without baseline CVD, effect estimates for possible depression were essentially unchanged (all-cause mortality: 1.69 [1.34–2.14]; CVD mortality: 1.89 [1.26–2.83]) (supplemental table 13). Third, only cause-specific mortality was available as a disease outcome in NHANES. CVD mortality reflects both the occurrence of an event, such as myocardial infarction or stroke, and survival after it. As incident CVD is more proximal to depression ascertainment, we used hospitalization for a first CVD event as an additional outcome in UK Biobank. While people with depression symptoms again experienced an elevated risk, the gradient was shallower than for CVD mortality (possible depression: 1.13 [1.05–1.22] versus 1.45 [1.29–1.62]) (supplemental table 14). Lastly, to provide further insight into underpinning mechanisms, we explored the relation of depression to other major causes of death. Point estimates for possible depression were also raised for all cancers (1.30 [0.93–1.82]), accidents (2.24 [0.90–5.62]), and influenza and pneumonia (2.30 [0.88–6.00]), although confidence intervals included unity; there was no association with Alzheimer’s disease (supplemental table 15).

## Discussion

Our analyses of data from multiple prospective cohort studies revealed a series of findings. First, net of covariates, depression symptoms were related to a marked elevation in the risk of both all-cause and CVD mortality in people with *and* without existing CVD. Second, the depression–mortality gradient was consistently steeper in the population initially free of CVD relative to those affected, although the differential did not reach conventional levels of statistical significance. Third, irrespective of CVD status, higher mortality rates were apparent even at sub-diagnostic levels of depression symptoms – that is, those which would not denote the need for follow-up using the PHQ-2 screening device. Fourth, direct comparison with conventional risk factors for, and social determinants of, CVD and all-cause mortality revealed that hazard ratios for possible depression were similar to, and often higher than, those for these factors. Fifth, in people with and without existing CVD who, based on their baseline characteristics, were otherwise members of the lower-risk strata, a similar depression–death gradient was apparent. This suggests that the excess mortality risk associated with depression symptoms is not mitigated by successful control of, or constitutionally lower, established biological (e.g., blood pressure, cholesterol) and lifestyle risk factors (e.g., physical activity, body weight).

### Comparison with existing studies

To our knowledge, this is the first direct comparison of the impact of depression symptoms on mortality risk in people with and without extant CVD, and the first to explore the impact of depression on death in low-risk subgroups. In an aggregation of published results from studies of people with and without existing CVD, the same magnitude of relationship for depression and mortality was found in each population subgroup; however, many of these studies captured psychological wellbeing, which encompasses an array of psychosocial characteristics, including anxiety and self-esteem, rather than depression per se.^4^

Other psychological factors have been examined in similar contexts to the present study, albeit rarely. In a pooled analysis of seven cohort studies, job strain -- a correlate of depression^33^ - - was associated with higher all-cause mortality in men with pre-existing cardiometabolic disease but not in men without this co-morbidity or in women.^34^ In another meta-analysis of prospective cohort studies, lower conscientiousness, one of the Big Five personality traits, was associated with higher rates of death ascribed to coronary heart disease and the size of the effect estimates did not differ according to baseline CVD.^35^

### Study strengths and weaknesses

Our work has some strengths, including the capture of depression symptoms using the same instrument in all included studies. Relatedly, the specificity of measurement of this psychological trait as opposed to an array of distress indicators used in other large-scale studies^10,13^ simplifies judgments about the role of depression in the primary and secondary prevention of CVD. The use of sizeable prospective cohort studies which permit scrutiny of the depression–mortality association at scale, so facilitating dose-response and subgroup analyses, and the surveillance of mortality by linkage to electronic registries, with very low rates of attrition, are other advantages of our work.

Our work is of course not without its shortcomings. First, depression symptoms were captured on a single occasion; while studies with repeat measurement of this psychosocial trait show a reasonable degree of stability, inevitably some people with scores indicative of depression will experience remission, while others will develop new symptoms.^36,37^ That this time-dependent variation in depression is likely to be non-differential with respect to mortality would tend to suggest an underestimation of the strength of the relationship between this psychological characteristic and mortality. Second, as a screening device, the PHQ-2 does not provide a diagnosis of depression – no self-completion scale does – but instead identifies higher risk groups for referral to a health professional for a face-to-face assessment and/or the completion of a more detailed inventory. Its brevity relative to other devices also means the array of depression symptoms is narrow. Third, our findings are based on data from the UK and US populations only, which raises questions about the extent to which they are transportable to other societies; however, recent data from the PURE collaboration have demonstrated a similar impact of depression on mortality risk across economically disparate regions.^8^

Fourth, residual confounding, a perennial problem in observational studies that hampers causal inference, is undoubtedly germane to our work. While included studies captured a breadth of risk factor data, as described, some risk indicators were not collected. A further issue is that of reverse causality – in essence, a form of confounding – whereby physical illness undetected at study induction causes heightened depression and it is the former that is in fact responsible for a higher burden of mortality. To address this, we excluded deaths occurring in the first 3 years of surveillance – admittedly, a somewhat arbitrary choice – and the gradients remained. The few existing randomized controlled trials of depression treatment in CVD patients co-morbid with the psychological disorder, which should circumvent the challenges of confounding, indicate no difference in survival between intervention and control groups.^38^ When analyses were restricted to subgroups of people successfully treated for depression, however, there was a suggestion of prognosis being more favorable in the intervention arm.^39,40^ The small size and short follow-up typifying these trials have, however, led to endpoint rarity and inadequately powered analyses.^5^ The only trial of depression treatment in a non-patient group of which we are aware was a cluster-randomized trial of depression care management in primary care, so complicating inference about the role of depression control at the level of the individual.^41^ While the logistical challenges of an individually randomized trial may be prohibitive, target trial emulation,^42^ which has been used to compare mortality in people with treated and untreated psychiatric disorders,^43^ could be applied to pharmacologically treated and untreated depression.

### Plausible mechanisms

Behavioral, social, and biological characteristics have been advanced to underpin the depression–mortality gradient. The notion that people with depressive symptoms may self-medicate with nicotine and ethanol in addition to adopting a sedentary lifestyle was supported in our analyses of baseline data where we saw a higher prevalence of cigarette smoking, alcohol intake, and inactivity in people with a higher burden of depression symptoms. We did, however, adjust for these differences in health behaviors and psychosocial characteristics and, while the association was attenuated, the gradient held. While we included the biological variables body mass index, systolic blood pressure, total cholesterol, and pulmonary function (UK Biobank only) in the multivariable models, other candidate covariates – platelet aggregation and thrombosis – were not captured herein. In addition to these vascular disease-specific mechanisms, that depression was also associated, albeit imprecisely, with a diverse range of mortality endpoints in NHANES, including all cancers combined, unintentional injury, and influenza and pneumonia, may implicate some as-yet-to-be-identified shared susceptibility.

In conclusion, our findings suggest that, in people with and without established CVD, the association between depression and mortality risk was independent of conventional risk factors and at least as strong as most of them. That excess mortality in low-risk people with depression was also found implicates a need for identification and treatment of this psychiatric disorder for the avoidance of CVD and premature death.

### Funding

The present paper received no direct funding. GDB is supported by the UK Medical Research Council (MR/P023444/1; MR/X003434/1) and the US National Institute on Aging (1R56AG052519-01, 1R01AG052519-01A1).

### Contributions

GDB generated the idea for the present analyses, developed the analytical plan, and wrote the manuscript. FKH developed the analytical plan, analyzed the UK Biobank data, and commented on the manuscript. SEM developed the analytical plan, analyzed the NHANES data, and commented on the manuscript. SB commented on the manuscript.

### Data availability

NHANES data are free to download from the Centers for Disease Control and Prevention (https://wwwn.cdc.gov/nchs/nhanes/). Analysis of UK Biobank was conducted under Resource Application Number 71392. These data are available for analyses at cost via the study’s Research Analysis Platform (https://www.ukbiobank.ac.uk/use-our-data/research-analysis-platform/). Neither dataset is available from the authors.

